# Impact of ethics education on ethical competence of undergraduate nursing students: A Quasi-experimental study

**DOI:** 10.64898/2026.12.21.26371086

**Authors:** Emmanuel Sakyi, Claudia M. Davis

**Affiliations:** Sue and Bill Gross School of Nursing, University of California, Irvine, USA

**Keywords:** Nursing ethics, ethics education, nursing students, ethical competence, ethical decision-making scale, ethical sensitivity, ethical judgement, ethical motivation, ethical action, active learning

## Abstract

**Background:** Developing ethical competence is critical for nursing students in their future practice. Nursing ethics education uses a range of teaching approaches to prepare nursing students for ethical dilemmas they may encounter. This study aims to examine the impact of a multicomponent ethics educational intervention on the ethical competence of undergraduate nursing students.

**Methods:** We conducted a quasi-experimental study using a one-group pretest-posttest approach among undergraduate students at a public-research intensive university. The ethics educational intervention combined lectures, curated readings, select videos, group discussions, active learning modalities, and writing workshops. To broaden students’ understanding of the ethical framework globally, students worked in dyads to write an essay comparing the American Nurses Association Code of Ethics with a chosen international country’s nursing code and presented their findings orally in class. Students completed the Ethical Decision-Making Competence Scale (EDM-CS) before and after the ethics module. We used paired sample t-tests to assess change in total and subscale EDM-CS scores after implementing this intervention.

**Results:** Among the 60 eligible students, 47 students completed baseline demographic questionnaire, 46 completed pretest EDM-CS, whilst 37 completed the posttest EDM-CS questionnaire. The mean total EDM-CS scores increased by 4.87 (95% CI: 2.18 - 7.55, p < 0.001). Mean scores also increased significantly for ethical judgment (1.49), ethical sensitivity (1.38), and ethical motivation (1.16) subscales. The change in ethical action subscale was 0.84 but did not reach statistical significance (95% CI: −0.30 - 1.98, p = 0.145).

**Conclusions:** Undergraduate nursing students reported higher ethical competence after the multicomponent ethics educational intervention. Nursing ethics educators should consider using multicomponent active teaching methods to prepare nursing students for ethical dilemmas in nursing practice. Further studies with larger sample sizes, comparison groups and longer follow-up should examine whether improvements in ethical competence remain and translate into ethical action in clinical settings.

## Background

Nurses often encounter ethical challenges in their practice where patients’ needs and preferences, professional responsibilities, and clinical priorities may conflict [1, 2]. Ethical competence, which describes the ability to recognize ethical dilemmas and make decisions that align with acceptable standards is therefore critical for effective and safe nursing practice [3]. Advances in healthcare technology and artificial intelligence (AI) add to the complexity of ethical dilemmas by raising questions about patient privacy, informed consent, AI use in clinical decisions, and the preservation of person-centered care [4]. These challenges highlight the importance of preparing nursing students to recognize ethical dilemmas, weigh competing obligations and ethical principles, and act on their decisions [5].

Ethics education helps prepare nursing students for the ethical challenges they will encounter in practice [5, 6]. Landmark studies have shown that nursing programs use a wide range of teaching methods, including lectures, simulations, debates, case-based learning, problem-based learning, group discussions, and reflections in preparing nursing students to deal with ethical dilemmas in practice [5, 7, 8]. Despite this range of teaching approaches, there is no consensus on which teaching method best develops ethical competence in nursing students [9, 10]. A combination of multiple active learning methods (hereby referred to as a multicomponent approach) in ethics education offers a potential effective way to improve ethical competence among nursing students [11].

Adopting a multicomponent approach in ethics education gives nursing students different ways to actively engage with ethical problems. Chi and Wylie’s [12] Interactive, Constructive, Active, and Passive (ICAP) framework explains that through active learning approaches, students can deepen their understanding by generating their own explanations and building on one another’s ideas through dialogue. Using collaborative teaching activities such as writing in dyads, group presentations, and discussions can promote active learning by giving students opportunities to actively engage with ethics education contents, consider different perspectives and critically examine their ethical reasoning [7, 13]. Moreover, examining nursing codes of ethics from different countries may improve nursing ethics education by bringing global perspectives into classroom discussions. Examining the ethical principles shared by different codes of ethics and their application in other countries give students opportunities to consider diverse perspectives and improve ethical reasoning [14]. Previous studies have examined different aspects of ethical competence among nursing students, including ethical sensitivity, ethical judgment, and ethical motivation [5, 15–17]. However, there remains a knowledge gap on the most effective method for nursing ethics education.

*Frameworks for Professional Nursing,* an upper division writing course, was redesigned to give students more opportunities to work collaboratively, critically analyze ethical situations, and incorporate global perspectives into ethics education. As part of this multicomponent ethics education approach, we replaced an ethics quiz with a dyadic writing activity comparing the American Nurses Association (ANA) Code [18] and another country’s nursing code. The comparative analysis activity asked students to examine shared global nursing values, ethical principles of the codes, how codes are expressed, and how those values could guide a decision in nursing practice. The full intervention is described in our methods section. This study was therefore conducted to examine the impact of the multicomponent ethics educational intervention on ethical competence among undergraduate nursing students.

### Theoretical framework

The creation of the ethics education module was guided by Malcolm Knowles’ Theory of Andragogy which provides a framework for understanding the learning styles of adults and incorporates a pragmatic process [19]. Andragogy’s influence and impact has gained momentum in various disciplines, including nursing education[20], medicine education [21], and biomedical research [22]. Accordingly, Andragogy posits 6 assumptions, 1) The need to know [23]. Adults need to know and understand why they need to learn something before committing themselves to learn it [24] 2) Readiness to learn [25]. Adults need to know, be able to do and cope effectively with their real-life situations [24] 3) The learner’s self-concept [25]; Adults have a self-concept of being responsible for their own decisions. More specifically they resent and resist when others impose their own will upon them [24] 4) Incorporation of the role of the learners’ experiences [25]; adults have a wealth of lived experiences with greater depth and volume in comparison to youths, thus the richest resource for learning may reside within the adult learners themselves [24] 5). Orientation to learning [25]; adults are focused on problem centered, task-oriented, or life-centered in their orientation to learning [24] 6) Motivation [26]; adults are driven by some external factors such as better paying jobs, career options, promotion, etc. [24]. As cited previously, Malcolm Knowles’ Andragogical Framework represents a gold-standard for teaching adults, and his assumptions were the foundation to create the module and assignments.

## Methods

### Study Design and Participants

This study used a quasi-experimental design with a one-group pretest-posttest approach to evaluate the impact of a multicomponent nursing ethics education on the ethical competence among undergraduate nursing students. The study was conducted among undergraduate nursing students enrolled in the *Professional Frameworks in Nursing,* an upper division writing course, at a public research-intensive university, offered each academic year. Sixty students were enrolled in the course for the fall 2026-2027 academic year. The course content covered areas including professional frameworks, nursing theory, health policy, jurisprudence and regulation, patient safety, nursing ethics, cultural humility, and interprofessional communication. Each class session lasted 4 hours and 50 minutes over a period of 10 weeks, and included 10-15 minutes breaks. The study protocol was approved by the University of California, Irvine Institutional Review Board as self-exempt (IRB approval # 2437).

### Sample Size Calculation

A priori sample size calculation using G*power [27] showed that 34 matched pairs were required to detect a moderate effect size (Cohen’s *d*_z_ = 0.50) for mean change in total EDM-CS scores using a two-sided paired t-test with 80% power and a significance level of 0.05.

### Data Collection Tools

Study data were collected using descriptive demographic form and the Ethical Decision-making Scale (EDM-CS) [28].

### Descriptive Demographics Questionnaire

We developed a descriptive demographic questionnaire to collect data on participants’ age, year in school, transfer status, previous healthcare experience, years of experience, and first-generation status.

### Ethical Decision-making Competency Scale (EDM-CS)

Students’ ethical competence was measured at pretest and posttest using the ethical decision-making competence scale (EDM-CS). The EDM-CS is a self-reported 18-item tool developed to assess ethical competence among nursing [28]. Pai & Hwu [28] identified four domains (ethical judgement, ethical sensitivity, ethical motivation and ethical action) of ethical competence in nursing based on Rest’s Four-Component Model [29, 29]. The first component, ethical judgment (5 items) refers to the ability to remain neutral encountering ethical dilemmas involving patients and their families. Ethical sensitivity (5 items) is the ability to recognize ethical issues patients face and express them while ethical motivation (4 items) involves the ability to recognize when a situation requires an ethical response, understand the available options, and implement it. Lastly, ethical action (4 items) is the ability to act with bravery and confidence, communicate care well in ethics related situations.

The EDM-CS was initially validated among nursing students in Taiwan and achieved an overall Cronbach’s alpha of 0.90 and Cronbach’s alpha greater than 0.73 across the four subscales. In our sample, Cronbach’s alpha of the overall EDM-CS was 0.93 at pretest and 0.88 at posttest. The four subscales achieved acceptable Cronbach’s alpha (≥0.72) except the ethical judgement subscale which achieved Cronbach alpha of 0.69 at pretest. An example item from the EDM-CS is “I can analyze the barriers to decision-making faced by patients and their families”. Participant responses on the EDM-CS items are recorded on scale ranging from Strongly Disagree (0) to Strongly Agree (4). The total score ranges from 0-72 with higher scores indicating higher ethical competence.

### Data Collection Procedures

The study team approached students and explained the eligibility criteria, study objectives, discussed study rationale and procedures (**Figure 1**). Students were informed that participation was voluntary, they could refuse to answer questions, and participation would not affect their course grades. All questions about participation were addressed by the study team. Eligibility criteria included; being an upper division student (third and fourth year); enrollment in the *Frameworks in Professional Nursing Course*, and provision of informed consent. The sixty enrolled students were screened for eligibility. Students were sent a study invitation link via RedCap [30]. Students who provided consent completed the pretest questionnaires before the ethics modules began. At the completion of the ethics module in its entirety, posttest questionnaires were emailed via RedCap to students who completed the pretest questionnaires.

**Figure 1.**
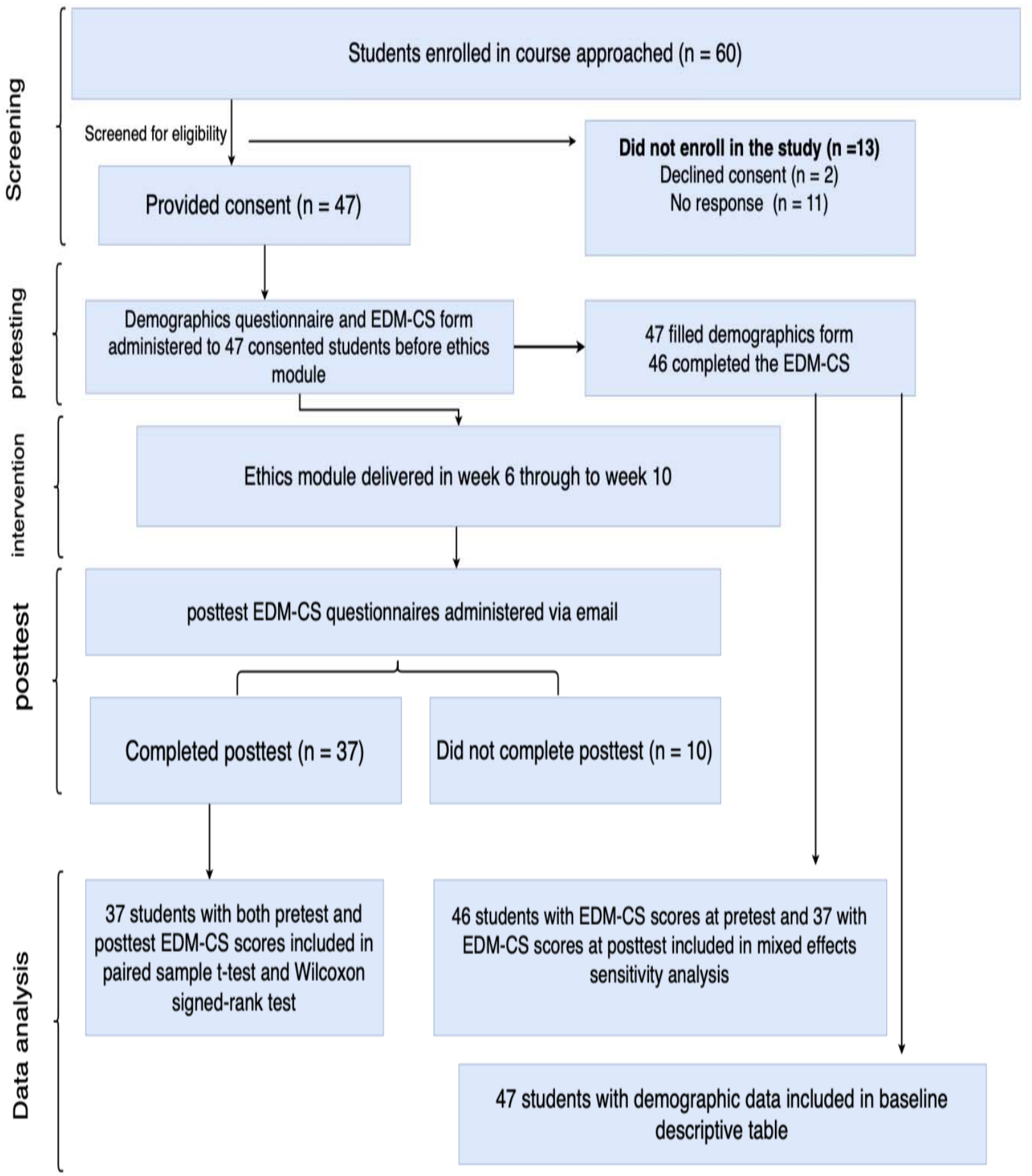
Flow Chart of Study Procedures.

### Nursing ethics educational intervention

Previously, the ethics modules consisted of assigned readings, lectures, a quiz, writing workshops, and an ethics essay paper examining an ethical scenario (**Table 1**). We redesigned the ethics module based on Bloom’s taxonomy [31–33] to promote active learning, critical thinking, collaboration, teamwork, and highlight global perspectives.

**Table 1.**
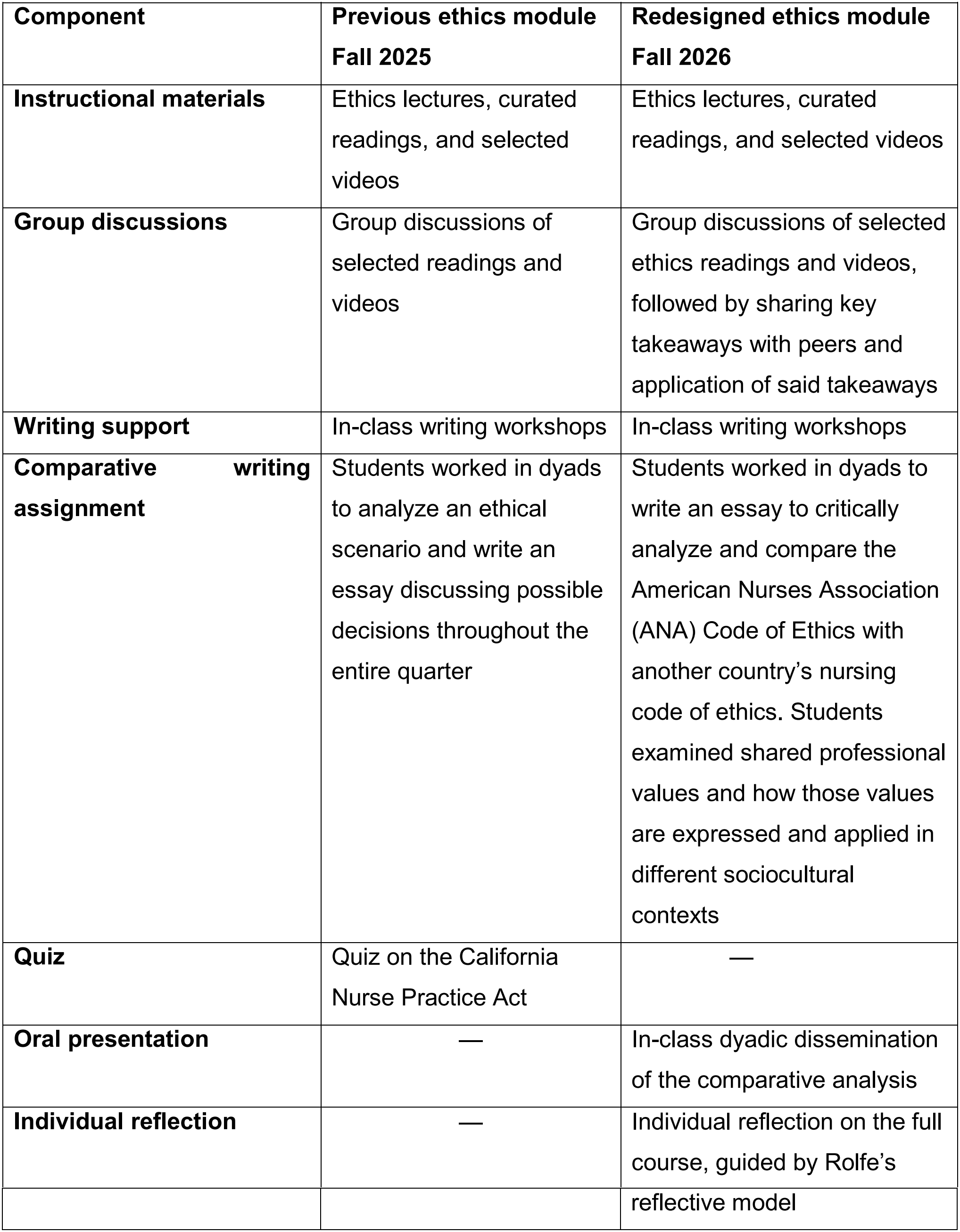
Comparison of Previous and Re-designed Ethics Module.

The learning outcomes of the redesigned ethics module included; examining the purpose and significance of professional nursing codes of ethics; identifying ethical principles underlying nursing codes of ethics; critically analyzing the similarities and differences between the ANA Code of Ethics and a selected nursing code of ethics from another country; examining how cultural, legal, social, and healthcare contexts may influence the content of code of ethics; application of code of ethics to ethical issues in nursing practice; demonstrating teamwork, academic writing and dissemination skills. Consistent with these learning outcomes, the ethics modules used a combination of teaching methods including lectures delivered by the course instructor, curated readings, selected videos of ethical scenarios, simulations, discussions sessions, and writing workshops. During weeks 6 through 10 of the quarter, students attended lectures and participated in class activities related to nursing ethics. The assignments were also modified so that students worked in randomly assigned dyads to write an essay critically comparing the ANA Code of Ethics with the code of ethics from another country. We conducted in-class writing workshops to give students dedicated time to work on the comparative essays with their partners. Each dyad presented their comparative analysis orally during the final class session in Week 10. After the in-class oral dissemination, students completed an individual reflection on their learning across the entire course using Rolfe’s reflective model which includes three criteria; what? (description and key findings), so what? (meaning and significance), and now what? (application to nursing practice) [34, 35].

### Data Analysis

All data analysis was conducted using R statistical software version 4.6.0. Descriptive tables were used to summarize the data using means and standard deviations for continuous variables, frequencies and percentages for categorical variables.

For our main analysis, we used paired sample t-test to examine change in overall ethical competence and the four subscales before and after the intervention. For paired t-tests, we included 37 participants who completed the EDM-CS questionnaires at both pretest and posttest. We conducted a two-sided Wilcoxon signed-rank test as a sensitivity analysis using the same 37 matched pairs. We also used linear mixed-effects models to assess whether the findings were similar when all available scores (46 at pretest and 37 at posttest) were included, accounting for repeated measurements within students.

## Results

**Table 2** presents the overall characteristics of our study participants. Forty-seven students participated in the pretest survey while 37 participated in the posttest, representing an attrition rate of 21.3% (10/47). The mean age of study participants was 20.3 years. Forty-four (93.6%) participants were in the third year of the nursing program, 17 (36.2%) were first generation students while 11 (23.4%) were transfer students. Fourteen participants (29.8%) indicated they had previous healthcare experience among whom 8 (57.1%) had less than 1 year experience.

**Table 2.** Baseline Descriptive Characteristics of Study Participants.

|  | **Overall (N=47)** |
|---|---|
| **Age, years** |  |
| Mean (SD) | 20.3 (0.845) |
| Missing | 3 (6.4%) |
| **Year in program** |  |
| Third year | 44 (93.6%) |
| Fourth year | 1 (2.1%) |
| Missing | 2 (4.3%) |
| **Transfer student** |  |
| Yes | 11 (23.4%) |
| No | 34 (72.3%) |
| Missing | 2 (4.3%) |
| **First generation** |  |
| Yes | 17 (36.2%) |
| No | 25 (53.2%) |
| Prefer not to answer | 2 (4.3%) |
| Missing | 3 (6.4%) |
| **Previous healthcare experience** |  |
| Yes | 14 (29.8%) |
| No | 30 (63.8%) |
| Missing | 3 (6.4%) |
| **Duration of healthcare experience(n=14)** |  |
| 1 year or less | 8 (57.1%) |
| More than 1 to 2 years | 5 (35.7%) |
| More than 2 years | 1 (7.1%) |
| **Type of healthcare experience(n=14)** |  |
| Caregiving | 2 (14.3%) |
| Nursing / medical assistant | 10 (71.4%) |
| Other healthcare experience | 2 (14.3%) |

SD= Standard deviation

### Changes in Ethical Competence

From our paired-sample t-test, the mean total EDM-CS score increased by 4.87 points from pretest to posttest among the 37 participants who had scores at both assessments (95% CI 2.18 to 7.55, p < .001) (**Table 3**). Similarly, there were significant increases in the mean scores of ethical judgement subscale by 1.49 (95% CI: 0.75 - 2.22, p < 0.001), ethical sensitivity subscale by 1.38 (95% CI: 0.59 - 2.17, p=0.001) and ethical motivation subscale by 1.16 (95% CI: 0.46 - 1.87, p = 0.002). The mean change in ethical action subscale was 0.84 (95% CI: -0.30 - 1.98, p = 0.145) but this change did not reach statistical significance. Both sensitivity analyses supported the primary findings. The linear mixed-effects models yielded similar results to the paired t-tests (**Additional file 1**), and the Wilcoxon signed-rank test also showed a significant pretest-to-posttest difference in EDM-CS scores (*V* = 507.5, p < 0.00).

**Table 3.** Changes in Pretest and Posttest EDM-CS Scores among Nursing Students.

| **Outcome** | **Pretest mean (SD)**<br>**N=37** | **Posttest mean (SD)**<br>**N=37** | **Mean change**<br>**(95% CI)** | **Cohen's dz** | **p-value** |
|---|---|---|---|---|---|
| Total EDM-CS<br>(0-72) | 53.54 (6.13) | 58.41 (7.98) | 4.87 (2.18 - 7.55) | 0.60 | **<0.001** |
| Ethical judgment<br>(0-20) | 14.89 (1.26) | 16.38 (2.40) | 1.49 (0.75 - 2.22) | 0.67 | **<0.001** |
| Ethical sensitivity<br>(0 -20) | 15.22 (2.39) | 16.59 (2.06) | 1.38 (0.59 - 2.17) | 0.58 | **0.001** |
| Ethical motivation<br>(0 – 16) | 11.59 (1.95) | 12.76 (2.29) | 1.16 (0.46 - 1.87) | 0.55 | **0.002** |
| Ethical action<br>(0-16) | 11.84 (2.09) | 12.68 (2.88) | 0.84 (-0.30 - 1.98) | 0.24 | 0.145 |

SD = standard deviation, CI = Confidence interval. Mean changes were calculated from unrounded scores. Differences between displayed means may vary by 0.01 points due to rounding.

## Discussion

Our study examined the impact of a multicomponent ethics education on nursing students’ ethical competence. At posttest, undergraduate nursing students reported significantly higher ethical competence after participating in the ethics educational intervention. Mean total EDM-CS scores increased by approximately five points at posttest. Similarly, ethical judgment, sensitivity, and motivation subscale scores also increased significantly after the intervention. However, we did not find a significant change in scores for the ethical action subscale. Sensitivity analysis produced findings similar to the primary analysis showing that our results were robust.

The significant improvement in ethical decision-making competence and the three subscales (ethical sensitivity, ethical motivation and ethical judgement) is consistent with findings from several ethics education studies among nursing students [11, 36–38]. For example, Chao et al. [36] reported significant improvements in ethical decision competence after participating in a nursing ethics course that incorporated interactive, web-based scenarios. Similarly, Lee and Hsiao [11] reported significant improvements in moral sensitivity after a nursing ethics course that integrated small-group discussions and ethical decision-making simulations. These findings demonstrate how multicomponent learning approaches have been associated with improvements in ethical competence. Despite improvements in the three subscales, there was no significant change in the ethical action subscale at posttest. This result may be due to the 37 matched pairs in our study which limited the study’s power to detect a small effect size (*d*_z_ = 0.24). Another possible explanation is that the intervention gave students opportunities to identify ethical concerns, weigh possible responses, and justify their decisions. These activities directly align with ethical sensitivity, judgment, and motivation. Conversely, ethical action involves the courage needed to communicate and act when in an ethical situation, which likely requires more time to develop when students encounter ethical dilemmas in clinical practice [28]. The classroom activities therefore might support students’ ethical reasoning more than their confidence (ethical action) in acting on those decisions. Clinical simulations and involvement in ward rounds offer alternative strategies to give students opportunities to speak up for patients, communicate difficult decisions, and build on their confidence to act in ethical situations [39, 40].

The study findings add to the existing evidence that suggests ethics education can help prepare nursing students for the ethical dilemmas they will encounter in practice [7]. The improvements in ethical competence suggest that students felt better prepared to address ethical challenges in their practice. Developing these abilities is critical for nursing practice because nurses must consider patients’ preferences, explain the reasoning behind care decisions, and advocate for patients when priorities conflict [5]. For nursing educators, our findings support the use of multicomponent teaching approaches (combining multiple active learning strategies) to give students multiple opportunities to actively engage, discuss ethical dilemmas, and critically examine the reasoning behind their ethical decisions. Group-based discussions, writing workshops, dyadic writing activities and presentations allow students to hear how their peers interpret the same ethical issue and reconsider their own perspectives [41]. In response to the course evaluation prompt of ‘which aspects of this class did you feel contributed most to your learning? Anecdotal evidence from one student revealed the following: “the writing assignments helped me strengthen my writing, critical thinking, and reflection on ethical nursing practice that prioritizes cultural humility and patient-centered compassionate care. Another student responded, “I really liked the sharing out activities in class because it helps me recognize what others learned as well.” The study by Tsuruwaka and Asahara [42] also showed that narrative writing helped nursing students recognize their assumptions and consider how other factors shaped ethical issues in practice. The writing approach used in our study offers an innovative way to bring global perspectives into nursing ethics education. The dyadic writing approach encouraged dialogue, collaboration, and gave students the opportunity to consider alternative perspectives. In fact, anecdotal comments from the course evaluation to the following prompt ‘which aspects of this class did you feel contributed most to your learning?’ Student responses such as “In-class activities fostered group collaboration and helped me grow in my communication skills” (Student written evaluation, 2026) contributed positively to their learning experience. Similarly, by comparing and analyzing the nursing codes of ethics from different countries, students learnt how ethical principles in nursing may be expressed and applied in diverse sociocultural contexts. Working in dyads and presenting their analysis in class gave students opportunities to explain their reasoning and work through interpretations and improve communication skills. In fact, another response to the aforementioned course evaluation prompt, similar responses were noted “the writing assignments helped me strengthen my writing, critical thinking, and reflection on ethical nursing practice that prioritizes cultural humility and patient-centered compassionate care.” (Student written evaluation, 2026). Thus, these skills are relevant to clinical practice, where nurses often rely on collaboration, effective communication skills, and professional relationships to address ethical dilemmas [43].

## Strengths and Limitations

Strengths of this study include the innovative use of dyadic comparative writing approach. To the best of our knowledge, our study is the first study to use the four-domain EDM-CS questionnaire in a U.S. population, extending the EDM-CS use beyond Taiwan. This study was conducted in a state-of-the-art classroom that facilitated the smooth incorporation of active learning modalities. Our study also has several limitations which should be considered when interpreting our study findings. First, our study included a small student cohort of 47 students limiting the generalizability of our findings. The small sample size limited our ability to detect small changes in mean EDM-CS scores. Ten students were lost to follow up which may have affected the results of our findings if their experiences were different. However, the mixed-effects sensitivity analysis yielded a similar pattern using available scores from students with incomplete follow-up. The EDM-CS uses self-reported responses which may be affected by social desirability bias. Lastly, because the ethics module used multiple teaching activities, the contribution of each specific activity could not be measured.

## Conclusion

Undergraduate nursing students reported higher ethical decision-making competence after a multicomponent ethics intervention, with significant improvements in ethical sensitivity, judgment, and motivation. Nursing ethics educators should consider using a multicomponent teaching approach that integrates group discussions, dyadic writing, and comparisons of international nursing codes of ethics to prepare students for the complex ethical nature of nursing practice. Based on our results, future studies with larger samples, comparison groups, longer follow-up and innovative approaches are needed to assess whether these improvements persist and translate into ethical action in healthcare settings.

## List of abbreviations

AI: Artificial intelligence
CI: Confidence interval
EDM-CS: Ethical Decision-making Competence Scale
SD: Standard Deviation

## Acknowledgement

We thank all the students who participated in this study. We also thank the UC Irvine Division of Teaching Excellence and Innovation (DTEI) Scholars Program which provided funding to support to E. S. and C. M. D. to redesign the *Frameworks for Professional Nursing* course, Summer 2026.

## Funding

This study received no specific funding.

## Ethics approval and consent to participate

This study protocol was approved by the University of California, Irvine Institutional Review Board as self-exempt (IRB# 2437) and was conducted in accordance with university-required ethical regulations and the Helsinki Declaration. The study materials were administered after obtaining informed consent from participants.

## Consent for publication

Not applicable.

## Availability of data and materials

The datasets analyzed in this study are not publicly available to protect participant confidentiality, as the data were collected from a small cohort enrolled in a single nursing course. Anonymized data are available from the corresponding author on reasonable request, subject to applicable consent and institutional requirements.

## Competing interests

The authors declare no competing interests with respect to the research, authorship, and/or publication of this article.

## Author contribution

E.S. and C.M.D. conceptualized the study. C.M.D. taught the course and implemented the multicomponent ethics educational intervention. E.S. developed the statistical analysis plan, set up the study questionnaires in REDCap, and performed the statistical analyses. C.M.D. obtained ethical approval and reviewed the analyses. Both authors collected the data, wrote, and reviewed the manuscript. Study procedures were supervised by C.M.D.

## Author information

E.S. is a registered nurse and PhD student in Nursing Science at Sue & Bill Gross School of Nursing, University of California, Irvine. E.S. has served as a teaching assistant three times for the *Frameworks for Professional Nursing Course*.

C.M.D. Ph.D., RN, M.N., C.N.S, P.H.N. Sue & Bill Gross School of Nursing, University of California, Irvine. She has extensive experience teaching undergraduate and graduate nursing students and teaches *Frameworks for Professional Nursing*. Her research includes breast cancer survivorship, active learning strategies, andragogical teaching & learning approaches

## Notes

### Competing Interest Statement

The authors have declared no competing interest.

### Author Declarations

IRB of University of California, Irvine gave ethical approval for this work

