## Additional file 1 for "Impact of ethics education on ethical competence of undergraduate nursing students: A Quasi-experimental study"

**Additional file 1. Mixed-effects sensitivity analysis of EDM-CS scores**

| **Outcome** | **Baseline**  **Mean (SD)**  **N=46** | **Follow-up**  **Mean (SD)**  **N=37** | **Model-estimated change (95% CI)** | **p-value** |
| --- | --- | --- | --- | --- |
| Total EDM-CS | 53.76 (6.65) | 58.41 (7.98) | 4.73 (2.18 to 7.27) | **<0.001** |
| Ethical judgment | 15.00 (1.69) | 16.38 (2.40) | 1.42 (0.71 to 2.13) | **<0.001** |
| Ethical sensitivity | 15.22 (2.51) | 16.59 (2.06) | 1.38 (0.62 to 2.14) | **0.001** |
| Ethical motivation | 11.78 (2.06) | 12.76 (2.29) | 1.07 (0.40 to 1.74) | **0.003** |
| Ethical action | 11.76 (2.24) | 12.68 (2.88) | 0.91 (-0.15 to 1.97) | 0.101 |

SD=Standard deviation, CI=Confidence interval. Means and SDs summarize all available scores at each assessment. Changes are model estimates for follow-up minus baseline, with a student-level random intercept.
